# Declining Adherence to Dietary Approaches to Stop Hypertension (DASH) Diet Among US Adults with Self-Reported Hypertension: NHANES 2003–2023

**DOI:** 10.64898/2026.12.30.26371738

**Authors:** Vijaya Parameswaran, Anjali Phalke, Christopher Gardner, David J. Maron

**Affiliations:** Stanford Prevention Research Center, Department of Medicine, Stanford University School of Medicine, Stanford, CA; School of Global Public Health, New York University, New York, NY

## Abstract

We examined trends in Dietary Approaches to Stop Hypertension (DASH) diet adherence among 16,038 US adults with self-reported hypertension using National Health and Nutrition Examination Survey (NHANES) data from 2003-2018 and 2021-2023. DASH adherence was assessed using a nine-component nutrient score. Multivariable-adjusted DASH adherence declined from 14.3% in 2003-2010 to 11.8% in 2011-2018 and 8.3% in 2021-2023. Corresponding adjusted mean DASH scores declined from 2.44 to 2.34 and 2.08. Between 2011-2018 and 2021-2023, attainment declined significantly for six of nine nutrient targets, despite improved sodium-target attainment. In 2021-2023, fewer than 3% of adults met the potassium target and fewer than 7% met the fiber and magnesium targets. Lower adjusted odds of DASH adherence were observed among non-Hispanic Black adults and adults with obesity or prior stroke. These findings underscore the need for more effective strategies to support DASH implementation among adults with hypertension.

## Introduction

The Dietary Approaches to Stop Hypertension (DASH) diet, rich in fruits, vegetables, and low-fat dairy and reduced in saturated fat and cholesterol, is among the most effective nonpharmacological approaches to lowering blood pressure.[1,2] Despite this evidence, Mellen et al. documented low DASH adherence among US adults with hypertension using National Health and Nutrition Examination Survey (NHANES) data from 1988–1994 and 1999–2004.[3] Since then, dietary guidelines have increasingly emphasized heart-healthy dietary patterns, and national sodium-reduction initiatives have been introduced.[4,5] Whether these efforts have translated into improved population-level DASH adherence among Americans with elevated blood pressure most remains unknown. We examined DASH adherence and its demographic and clinical correlates among US adults with self-reported hypertension from 2003 through 2023.

### Data Source and Methods

We used data from NHANES, a series of cross-sectional surveys representing the civilian, noninstitutionalized US population through a complex, multistage probability design. The analytic sample included 16,038 nonpregnant adults aged ≥20 years with self-reported hypertension, a completed single 24-hour dietary recall, and valid dietary sample weights (2003–2010, n=6914; 2011–2018, n=7249; 2021–2023, n=1875).

Dietary intake was assessed using a single 24-hour dietary recall. A nine-component DASH nutrient score was constructed from foods and beverages based on the framework reported by Mellen et al., encompassing total fat, saturated fat, protein, cholesterol, fiber, calcium, magnesium, potassium, and sodium.[3] Macronutrients were expressed as percentages of total energy intake; remaining nutrients were indexed per 1000 kcal. Each component was scored 1 point for meeting the full DASH target, 0.5 points for meeting an intermediate target, or 0 otherwise; participants with a total score ≥4.5 were classified as DASH adherent.

All analyses accounted for NHANES strata, primary sampling units, and dietary sample weights. Survey-weighted linear and logistic regression compared mean DASH score, adherence, and nutrient-target attainment across the three pooled periods. Multivariable-adjusted nutrient-target attainment for consecutive period comparisons is depicted in Figure 1. Multivariable models are adjusted for age, total energy intake, sex, race/ethnicity, educational attainment, poverty-income ratio, and diabetes. Adjusted period estimates were standardized to the 2003–2018 covariate distribution (n=14,617 complete cases). An expanded logistic model included body mass index (BMI), high cholesterol, coronary heart disease, stroke, and congestive heart failure (n=13,340; Figure 2). Two-sided P values were not adjusted for multiple comparisons.

**Figure 1.**
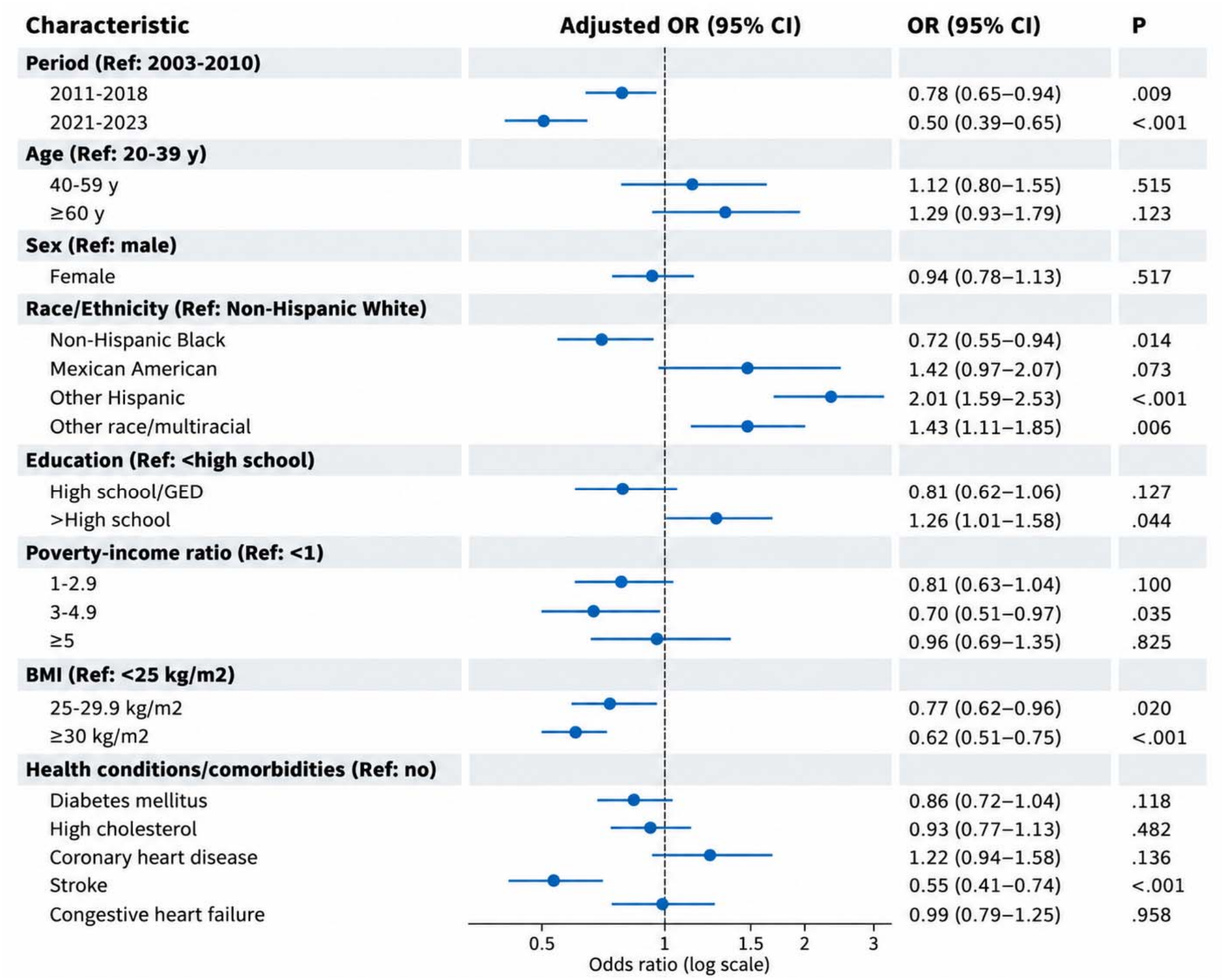
Multivariable predictors of DASH dietary adherence among US adults with self-reported hypertension, NHANES 2003–2023 Adjusted odds ratios and 95% confidence intervals from a single survey-weighted logistic regression (n=13,340) defining DASH adherence as a score ≥4.5, with 0.5 points for intermediate nutrient targets. The model includes survey period, age, energy intake, sex, race/ethnicity, education, poverty-income ratio, BMI, diabetes, high cholesterol, coronary heart disease, stroke, and congestive heart failure. Energy intake was included but not displayed. The dashed vertical line denotes an odds ratio of 1.0. P values are not adjusted for multiple comparisons.

**Figure 2.**
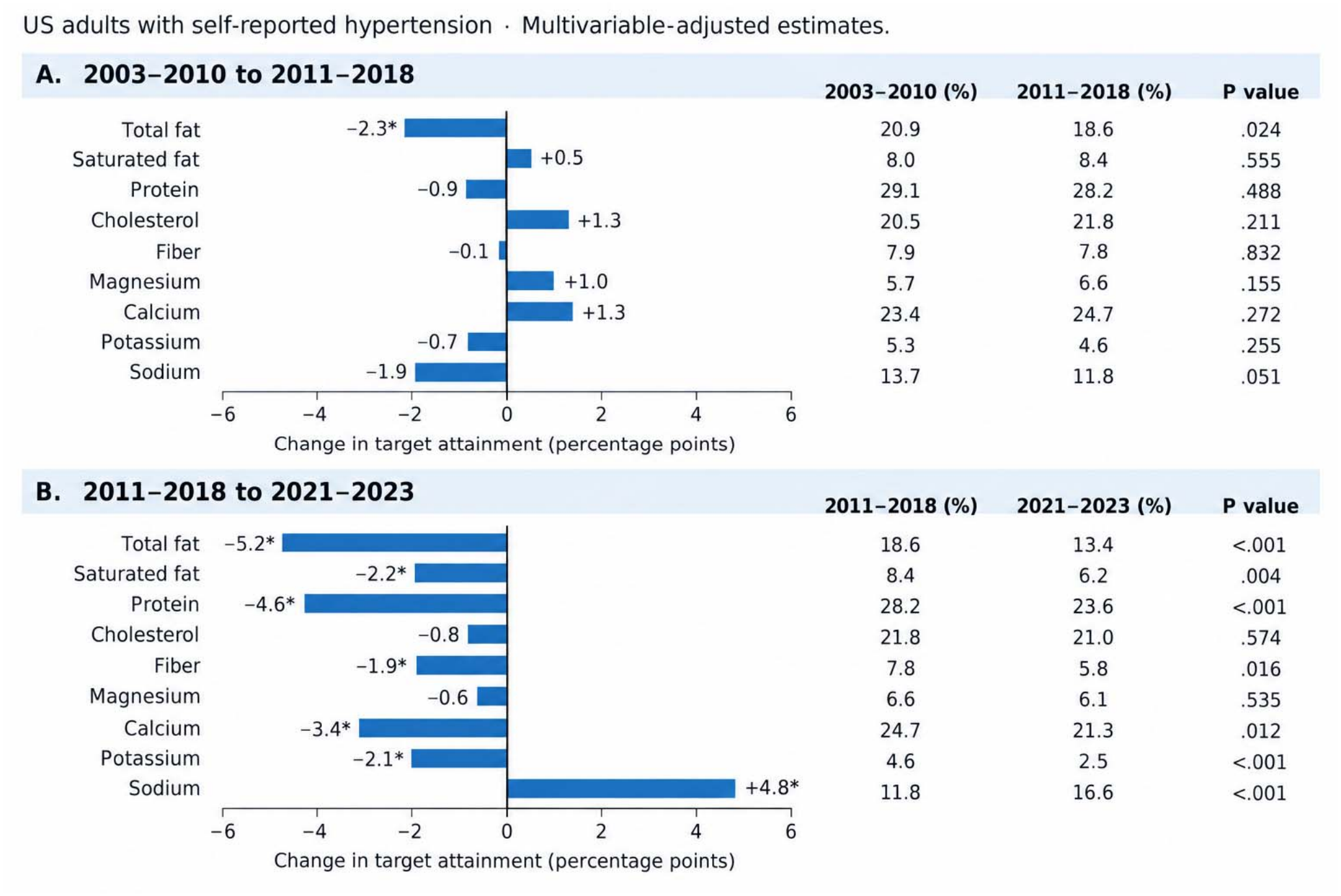
Changes in multivariable-adjusted DASH nutrient-target attainment among US adults with self-reported hypertension, NHANES 2003–2023. Survey-weighted, multivariable-adjusted percentages of adults attaining each full DASH nutrient target are shown for 2003–2010, 2011–2018, and August 2021–August 2023. Bars indicate percentage-point differences for consecutive period comparisons. Models were adjusted for age category, total energy intake, sex, race/ethnicity, education, poverty-income ratio, and diabetes and standardized to the 2003–2018 covariate distribution (complete-case n=14,617). Full targets were: total fat ≤27% of energy; saturated fat ≤6% of energy; protein ≥18% of energy; cholesterol ≤71.4 mg/1000 kcal; fiber ≥14.8 g/1000 kcal; magnesium ≥238.1 mg/1000 kcal; calcium ≥590.5 mg/1000 kcal; potassium ≥2238.1 mg/1000 kcal; and sodium ≤1142.9 mg/1000 kcal. *P*<.05 indicates a two-sided period comparison; nutrient-level comparisons were exploratory and unadjusted for multiple comparisons.

## Results

The survey-weighted prevalence of self-reported physician-diagnosed hypertension among US adults was 31.7% (approximately 64.5 million adults) in 2003–2010, 33.8% (76.2 million) in 2011–2018, and 32.2% (76.9 million) in 2021–2023, with no statistically significant difference between periods (P=.703).

Multivariable-adjusted DASH adherence declined from 14.3% (95% CI, 12.9%–15.7%) in 2003–2010 to 11.8% (95% CI, 10.6%–13.0%) in 2011–2018 and 8.3% (95% CI, 6.8%–9.8%) in 2021–2023 (Figure 1). Corresponding adjusted mean DASH scores decreased from 2.44 (95% CI, 2.38–2.49) to 2.34 (95% CI, 2.28–2.40) then 2.08 (95% CI, 1.97–2.19), respectively. Both adherence and mean DASH score were significantly lower in 2011–2018 than in 2003–2010 (P=.009 and P=.031, respectively) and in 2021–2023 than in either earlier period (all P<.001).

Nutrient-target attainment patterns differed across periods (Figure 2). From 2003–2010 to 2011–2018, only total-fat target attainment declined significantly. From 2011–2018 to 2021–2023, attainment declined significantly for six of nine nutrient targets, whereas sodium-target attainment improved (P<.001). In 2021–2023, fewer than 3% of adults met the potassium target, and fewer than 7% met the fiber and magnesium targets.

In the expanded model (Figure 2), the odds of adherence were lower in 2021–2023 than in 2003–2010 (adjusted odds ratio [OR], 0.50; 95% CI, 0.39–0.65). Lower adjusted odds of adherence were observed among non-Hispanic Black adults compared with non-Hispanic White adults (OR, 0.72; 95% CI, 0.55–0.94), adults with obesity (BMI ≥30 vs <25 kg/m^2^; OR, 0.62; 95% CI, 0.51–0.75), and adults with prior stroke (OR, 0.55; 95% CI, 0.41–0.74).

## Discussion

In this nationally representative study of US adults with self-reported hypertension, DASH dietary adherence remained low and was lower in each successive pooled survey period from 2003–2010 through 2021–2023. Both mean DASH score and the proportion classified as DASH adherent were lowest in the most recent period, persisting after adjustment for demographic, socioeconomic, and clinical covariates. These findings extend those of Mellen et al. and indicate that, more than two decades after the original DASH trial and repeated guideline endorsement, the typical diet of US adults with hypertension remains poorly aligned with DASH recommendations.[1–4]

The sociodemographic patterning of adherence suggests that low adherence may reflect social and structural factors beyond individual knowledge or motivation. Non-Hispanic Black adults and adults with obesity or prior stroke had lower adjusted odds of adherence, identifying populations in which practical, culturally relevant nutrition support may be particularly important. The nutrient-level findings further clarify this gap. Fewer than 3% of adults met the potassium target and fewer than 7% met the fiber and magnesium targets in 2021–2023.

The observed decline in DASH adherence occurred despite substantial public health attention to dietary patterns and sodium reduction. Successive editions of the Dietary Guidelines for Americans increasingly emphasized healthier overall dietary patterns, with the 2010 and 2015–2020 editions explicitly discussing DASH.[7,8] The American Heart Association identified DASH as highly aligned with its 2021 dietary guidance.[4] National efforts included voluntary industry sodium targets and menu-labeling requirements for chain restaurants.[5,9] Notably, despite the overall decline in DASH adherence, improvement in sodium-target attainment is encouraging and warrants further research on the policy implications of sodium menu labeling. However, narrowly focused sodium interventions or representations of DASH as a low-sodium diet may be insufficient without also supporting adoption of the full DASH pattern. Collectively, these findings suggest that guideline evolution and endorsements, voluntary industry initiatives, and information-based labeling policies must be supported by comprehensive implementation strategies that improve overall nutritional quality.

Artificial intelligence–enabled tools, including large language models, may support the delivery of guideline-concordant nutrition information, although their use for personalized DASH meal planning requires further evaluation.[10] Future DASH implementation efforts should combine culturally adaptable food substitutions, practical meal-planning support, integration of nutrition services into hypertension care, and strategies that improve geographic access to affordable, DASH-concordant foods for marginalized subgroups.

### Limitations

NHANES is cross-sectional; differences across periods reflect population-level estimates rather than individual dietary changes or causal effects. Dietary intake was assessed using a single 24-hour recall, which may misclassify usual intake and DASH adherence. Changes in the administration of dietary interviews in 2021–2023 may affect comparability with earlier cycles.[6] Self-reported hypertension excludes undiagnosed cases, and harmonized race/ethnicity categories limit evaluation of some groups. Nutrient-target comparisons were exploratory and unadjusted for multiple comparisons.

### Strengths

This analysis provides the first twenty-year update to Mellen et al.,[3] applying a comparable DASH scoring framework to nationally representative data from 2003 to 2023. It characterizes adherence among U.S. adults with self-reported hypertension across demographic, socioeconomic, adiposity, and clinical subgroups, and identifies which individual nutrient targets remain least commonly achieved.

In conclusion, guideline endorsements and information-based initiatives alone have not translated into improved population-level DASH adherence. Research developing, identifying and implementing more effective DASH food-planning interventions delivered through community-accessible settings is urgently needed to support sustained and scalable dietary adherence across diverse populations.

## Data Availability

All data produced in the present study are available upon reasonable request to the authors

https://wwwn.cdc.gov/nchs/nhanes/

